# Effect of an AI Scribe on Nursing Productivity in Telephone and Chat-Based Primary Care: A Randomized Crossover Trial

**DOI:** 10.64898/2026.12.17.26370621

**Authors:** Ville Vartiainen, Jeremi Heikkinen, Suvi Hämäläinen, Enni Sanmark

## Abstract

**Background:** Artificial intelligence (AI) scribes may improve health care productivity by reducing documentation burden, but randomized evidence in nursing is limited. We investigated the effect of an AI scribe on nursing productivity in telephone and chat primary care consultations.

**Methods:** In this 8-week, open-label, randomized crossover trial, all nurses providing telephone and chat consultations were assigned to one of two sequences of four 2-week periods alternating between AI scribe access and usual practice. The primary outcome was the number of patient contacts per working day. Secondary outcomes were questionnaire-based perceptions; exploratory outcomes included contact duration, inter-contact intervals, and repeated contacts within 7 days. Effects were estimated with mixed-effects models adjusted for sequence and calendar date. Effect modification by consultation modality, between-nurse heterogeneity, and per-protocol effects were explored.

**Results:** The analysis included 29 nurses and 806 working days. AI scribe access increased daily contacts by 0.77 (95% confidence interval [CI], 0.02 to 1.53; P=0.04). The effect differed according to modality (P=0.009 for interaction): 1.60 additional contacts (95% CI, 0.61 to 2.59) in telephone and −0.45 (95% CI, −1.63 to 0.73) in chat consultations. In telephone consultations, the mean interval between contacts was 1.69 minutes shorter (P<0.001). The between-nurse standard deviation of the intervention effect was 1.38 contacts per day. In per-protocol analyses, the telephone effect was larger (2.39 contacts; 95% CI, 1.17 to 3.62).

**Conclusions:** Access to an AI scribe increased nursing productivity in telephone, but not chat, consultations, mainly by shortening intervals between contacts. Effects varied between nurses and depended on workflow, which should be considered when implementing AI scribes. (ClinicalTrials.gov number, NCT07750600.)

## Introduction

Ambient artificial intelligence (AI) scribes, which listen to the clinical encounter and draft a structured note for the clinician to review, have been adopted at unusual speed: in a 2024 survey, all responding US health systems reported adopting or piloting them, and national guidance now supports their deployment in the English National Health Service.^1^ This investment rests on two expectations: that AI scribes will relieve the burden on clinicians, and that they will release clinical capacity.^1,2^

The evidence supports the first expectation far better than the second.^3^ Randomized trials published since 2025 have shown improvements in burnout-related outcomes, but effects on documentation time have varied between scribe products and settings, from no significant change to around 20 minutes per day.^4–6^ Large observational studies point the same way. An early controlled study found no difference in EHR time or financial productivity between users and non-users.^7^ Later studies have reported modest reductions in EHR or documentation time^8–10^, with changes in visit volume ranging from none to less than one additional visit per week.^8,10,11^

This gap may partly reflect how difficult the effects of AI scribes on physicians’ work are to measure. In physicians’ practice, note writing is interleaved with order entry, inbox management and care coordination,^12^ and visit volume is typically set by appointment templates. Productivity has also been measured with metrics that capture throughput poorly: self-reported time savings were not associated with measured change in a large physician cohort and billing-based measures mix throughput with changes in coding intensity.^11,13^

Nurses are the largest occupational group in health care,^14^ and findings in physicians cannot be directly extrapolated to nurses.^15^ In first-contact telephone and digital services, nursing work is often organized around a shared queue of patients with each contact ending with a discrete documentation task. When demand exceeds capacity, time saved can go directly to the next patient waiting, and throughput can be measured from routine records as contacts handled. Chat consultations, being written, leave less documentation for an AI scribe to take over. Yet evidence on AI documentation in nursing is limited to small uncontrolled studies of speech-based tools,^16^ and, to our knowledge, no randomized trial of AI scribes in nurses has yet been published, although one has recently been completed (ClinicalTrials.gov NCT07456241).

We therefore conducted a randomized crossover trial of an AI scribe among nurses providing telephone and chat consultations in Finnish primary care. The design addressed the main limitations of previous studies: randomization removed the self-selection of early adopters and productivity was measured directly from routine records rather than from self-report or billing data. We hypothesized that, in a setting where time saved can be directly converted into additional contacts, access to an AI scribe would increase the number of patient contacts handled per working day. We also assessed nurses’ perceptions and explored inter-contact intervals, repeated contacts, and differences between consultation modalities and nurses.

## Methods

### Study design and setting

We conducted an open-label, randomized crossover study evaluating the effect of an AI scribe on nursing productivity in routine primary health care in the Wellbeing Services County of Kanta-Häme (Oma Häme), Finland, between September 21 and November 15, 2026. Oma Häme’s Digital Health and Social Services Centre handles urgent primary care contacts and care-needs assessments through telephone and chat services.

The study comprised four consecutive two-week periods (Figure 1). VV randomized nurses 1:1 to two opposing intervention sequences in R using a fixed seed, random permutation, and alternating allocation. Nurses and their supervisors were informed of the sequences before the study, and AI scribe licences were centrally disabled and reinstated accordingly. All 30 nurses providing telephone or chat consultations participated. A pretrial Monte Carlo simulation based on historical data before AI scribe adoption, assuming equal variances, indicated that the sample could detect approximately 3% changes in productivity (α=0.05, β=0.08).

**Figure 1:**
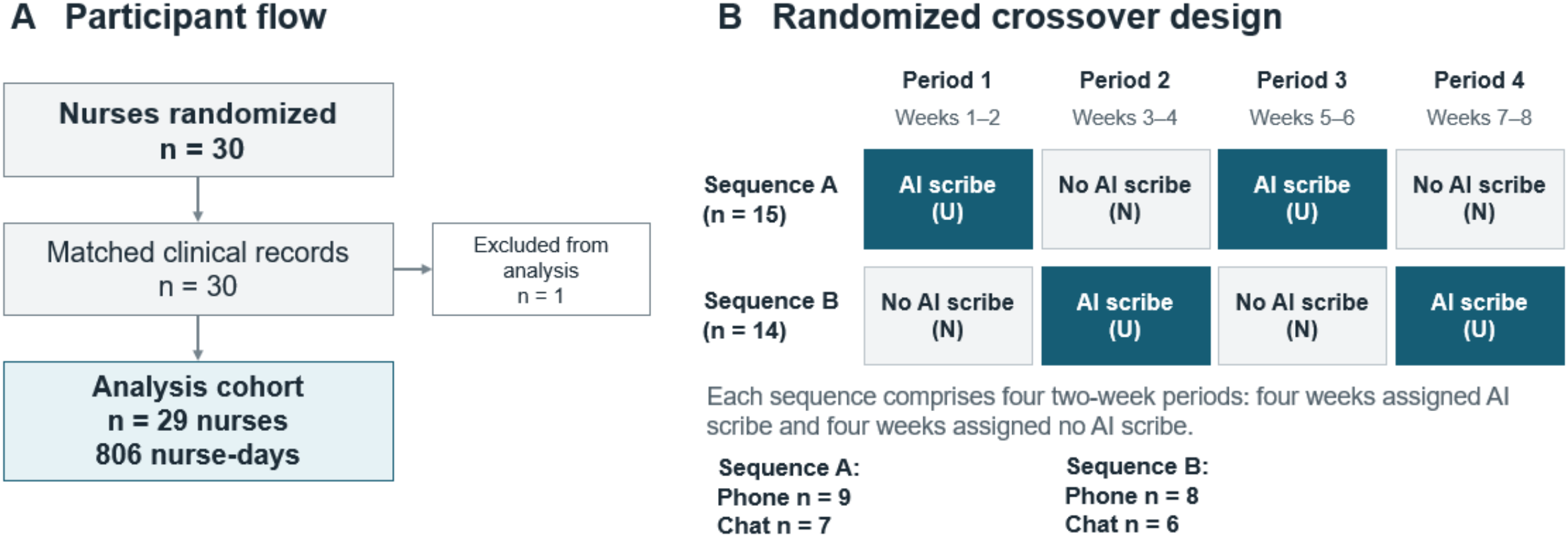
A Participant flow. One nurse was excluded from the analysis due to having patient contacts only during one period of the study. B study design with sequences illustrated.

During intervention periods, nurses were instructed to use the AI scribe Tandem (Tandem Health AB, Stockholm, Sweden) in Finnish. Tandem was first piloted in Oma Häme in November 2025, and licences were made available to all personnel in 2026. Before the trial, nurses received one hour of introductory training and had access to self-study materials, in-app guidance, and technical support.

During control periods, nurses followed usual documentation practices without access to Tandem. Chat consultations were preceded by SmartSymptomCheck (JST Health Care Solutions, Espoo, Finland), which generated summaries of patient-reported symptoms and characteristics. Nurses edited these summaries and manually documented advice and additional information. Telephone consultations were documented directly in the electronic health record. Neither the telephone platform, Telia ACE (Telia Company AB, Solna, Sweden), nor the chat platform was integrated with Tandem; in telephone consultations, Tandem captured call audio directly from the computer’s system audio, whereas in chat consultations nurses copied the conversation into Tandem manually.

An Oma Häme data analyst extracted routinely collected patient contact data, including patient, nurse and contact identifiers, consultation modality, date, time, type, and recorded duration. A contact was defined as direct telephone or chat communication between a nurse and a patient. Data were linked to randomized sequences using nurse identifiers.

AI usage data were extracted from Tandem Health’s production database, including consultation and note identifiers, pseudonymised nurse identifiers, and consultation start and end times. AI use was defined as an overlapping AI session during a recorded patient contact by the same nurse. Per-protocol sensitivity analyses included nurses with at least 10 unique logged AI interactions during the study. Tandem was used under Oma Häme’s existing service agreement, and Tandem Health provided the usage data.

### Outcome measures

The primary outcome was nursing productivity, defined as the number of patient contacts handled per nurse per working day or hour. A working day was defined as a calendar day during which a nurse had at least one recorded patient contact. As actual scheduled working hours were unavailable, working-day length was approximated from the contact records. Hourly productivity was calculated by dividing the number of daily contacts by the estimated working-day length. The time between contacts was defined as time outside the contacts (for each intercontact interval the difference between end of the prior and start of the latter one) recorded to the EHR and was modelled separately.

Secondary outcomes were self-reported time savings and perceived workflow, efficiency, workload and job satisfaction, measured on 5-point Likert scales. Because all nurses had used the AI scribe before the trial, the preregistered baseline questionnaire was omitted and only an end-of-study questionnaire was administered. It also assessed perceived documentation quality and patient safety, the net promoter score (NPS) for the AI scribe, and age, sex, native language, work experience and AI scribe training. The Finnish questionnaire and its English translation are in the supplementary material.

All other outcomes were not preregistered and are treated as exploratory.

### Statistical analysis

Linear mixed-effects models included randomized intervention assignment, sequence, and calendar date as fixed effects, with nurse-specific random intercepts. Effect modification by consultation modality was assessed using intervention-by-modality interactions and contrasts of estimated marginal means. Model assumptions, convergence, and singularity were assessed using standard diagnostic procedures.

Outcomes included daily contact volume, contacts per estimated working hour, estimated working-day length, contact duration, and repeated contacts within seven days of the index contact. Daily outcomes were analyzed at the nurse-day or nurse-day-modality level, and contact duration at the individual contact level.

Intervention effects were expressed as adjusted mean differences and relative percentage changes, with 95% confidence intervals (CIs) and two-sided P values. Degrees of freedom were estimated using the Satterthwaite approximation. CIs for relative effects were calculated using the log-scale delta method. Sensitivity analyses included nurse-period random intercepts and per-protocol analyses restricted to nurses with recorded AI use.

Between-nurse variation in intervention effects was explored descriptively using a mixed-effects model with nurse-specific random slopes for intervention assignment. Heterogeneity was summarized as the estimated standard deviation of the random slopes, expressed in contacts per working day.

All statistical analyses were performed using R (version 4.3.3; R Foundation for Statistical Computing, Vienna, Austria), with the lme4 (2.0.1), and emmeans (2.0.5) packages. Figures were generated using ggplot2.

### Ethical considerations

The ethical board of University of Helsinki reviewed the study and concluded that the study does not require prior ethical approval as the intervention is not targeted to health outcomes and use of both intervention and control documentation tools is normal practice in the clinical work. HUS Helsinki University Hospital and Oma Häme approved the study and gave their institutional research permits (HUS/334/2026 and OmaHäme/7273/13.01.00/2026). The trial was preregistered in clinicaltrials.gov [NCT07750600; first posted Aug 6, 2026]. The trial is reported according to the CONSORT extension for randomized crossover trials.

Tandem’s AI scribe is CE marked under the EU MDR as a Class IIa medical device and is therefore classified as high risk under the EU AI Act. Before the AI scribe was introduced, Oma Häme carried out a data protection impact assessment which was approved on Nov 10, 2025. During consultations, separate patient consent for the use of AI scribe is not sought, because clinical documentation is a statutory duty. The use of AI tools is declared in the privacy statement. The statement describes the use of AI in general terms without naming the product, and patients received no contact-specific information on its use. No audio was stored, and transcript and draft notes were encrypted and removed from the user interface after 30 days. Full protocol or English translation is available from corresponding author upon reasonable request.

## Results

Of the 30 nurses randomized, 29 were included in the analysis (Figure 1). One nurse was excluded because contacts were recorded during only one study period. Of the included nurses, 15 were assigned to sequence A and 14 to sequence B. Of the 29 nurses, 28 worked exclusively in either telephone or chat consultations, and one contributed contacts to both modalities. Clinical activity and estimated working hours are presented in Table 1, and model estimates in Table 2. Across all nurses, AI assignment increased contacts per working day by 0.77 (95% confidence interval [CI], 0.02 to 1.53; P=0.04) and contacts per estimated working hour by 0.09 (95% CI, 0.01 to 0.16; P=0.03) (Figure 2). The effect differed according to modality (P=0.009 for interaction), with 1.60 (95% CI, 0.61 to 2.59) additional daily contacts in telephone and −0.45 (95% CI, −1.63 to 0.73) in chat consultations. Estimated working-day length and contact duration did not change. Fifteen of 29 nurses (52%) answered the end-of-study questionnaire; their mean work experience was 15.5 years (range 1 to over 40), and mean self-reported AI scribe training 0.9 hours (range 0 to 2).

**Figure 2.**
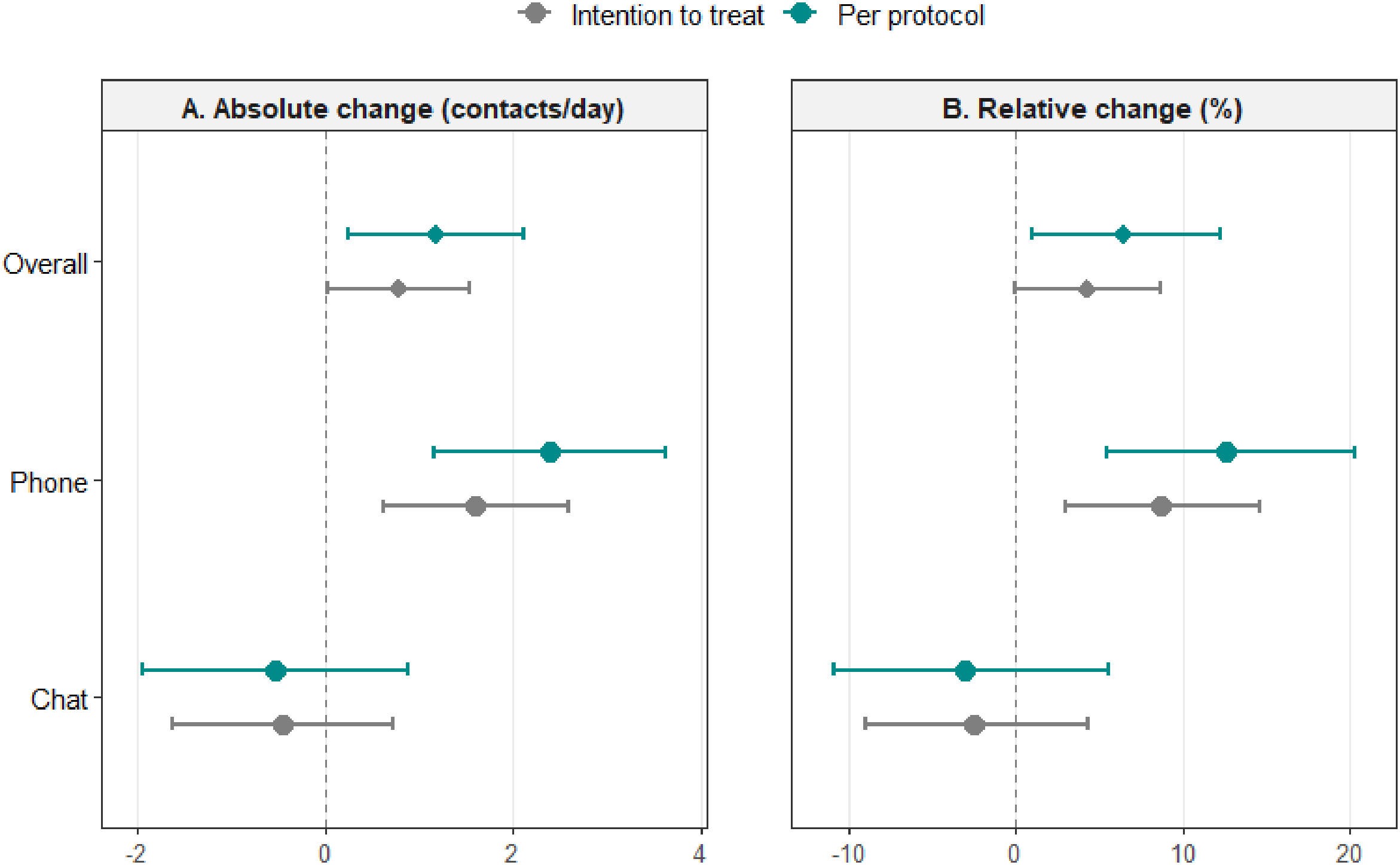
**A:** Absolute change in contacts per day from model adjusted values. **B:** Relative change in contacts per day from model adjusted values. Per protocol population consists of nurses with at least 10 unique AI-assisted documentations during the study.

**Table 1:** Descriptive statistics of the participants and working environment during the study.

|  | **Overall** |  | **Phone** |  | **Chat** |  |
| **Variable** | **No AI** | **AI** | **No AI** | **AI** | **No AI** | **AI** |
|---|---|---|---|---|---|---|
| Nurses, n* | 29 | 29 | 17 | 17 | 13 | 13 |
| Observed working days, n** | 411 | 395 | 250 | 234 | 162 | 162 |
| Working days per nurse, mean (SD) | 14.2 (3.7) | 13.6 (4.1) | 14.7 (3.5) | 13.8 (3.9) | 12.5 (4.1) | 12.5 (5.0) |
| Total estimated working hours | 2968.7 | 2849.6 | 1899.1 | 1785.9 | 1069.6 | 1062.7 |
| Estimated working-day length, h, mean (SD) | 7.2 (1.9) | 7.2 (2.0) | 7.6 (2.0) | 7.6 (2.2) | 6.6 (1.5) | 6.6 (1.4) |
| Patient contacts, n | 7505 | 7432 | 4484 | 4466 | 3021 | 2966 |
| Unique patients, n | 5810 | 5750 | 3533 | 3548 | 2424 | 2372 |
| Contacts per working day, mean (SD) | 18.3 (6.4) | 18.8 (6.7) | 17.9 (6.6) | 19.1 (7.0) | 18.6 (6.3) | 18.3 (6.3) |
| Contact duration, min, mean (SD) | 20.2 (11.1) | 20.1 (7.6) | 20.2 (6.9) | 20.4 (8.5) | 20.3 (15.4) | 19.8 (5.9) |
| Total recorded contact time, h | 2528.8 | 2493.2 | 1508.8 | 1516.0 | 1020.0 | 977.2 |
| Recorded contact time per day, min, mean (SD) | 369.2 (145.9) | 378.7 (146.5) | 362.1 (150.6) | 388.7 (160.7) | 377.8 (140.6) | 361.9 (121.7) |

\* One nurse worked in both modalities and \*\* during two days one nurse worked on both modalities. Therefore, the numbers on the row are not additive.

**Table 2:** Adjusted means and intervention effects from the linear mixed effects models. P Values for interaction indicate whether the intervention effect differs between consultation modalities.

|  | **Adjusted means (95% CI)** |  | **Intervention effect (95% CI)** |  |  |  |
|  | **No AI** | **AI** | **Absolute** | **Relative (%)** | **P Value** | **P Value for Interaction** |
|---|---|---|---|---|---|---|
| **Contacts per working day (ITT)** |  |  |  |  |  |  |
| Overall | 18.29 (16.75 to 19.83) | 19.06 (17.52 to 20.61) | 0.77 (0.02 to 1.53) | 4.2 (−0.1 to 8.7) | 0.04 | 0.009 |
| Phone | 18.53 (16.62 to 20.43) | 20.13 (18.23 to 22.03) | 1.60 (0.61 to 2.59) | 8.7 (3.0 to 14.6) | 0.002 |  |
| Chat | 17.97 (15.82 to 20.12) | 17.52 (15.34 to 19.70) | −0.45 (−1.63 to 0.73) | −2.5 (−9.0 to 4.4) | 0.45 |  |
| **Contacts per working day<br>(PP)** |  |  |  |  |  |  |
| Overall | 18.16 (16.12 to 21.12) | 19.31 (18.41 to 23.37) | 1.18 (0.25 to 2.11) | 6.4 (1.0 to 12.2) | 0.03 | 0.002 |
| Phone | 18.94 (16.33 to 21.55) | 21.33 (18.73 to 23.93) | 2.39 (1.17 to 3.62) | 12.6 (5.5 to 20.3) | 0.001 |  |
| Chat | 17.54 (14.81 to 20.28) | 17.01 (14.23 to 19.79) | −0.53 (−1.94 to 0.87) | −3.0 (−10.9 to 5.5) | 0.46 |  |
| **Contacts per estimated working hour** |  |  |  |  |  |  |
| Overall | 2.59 (2.41 to 2.78) | 2.68 (2.50 to 2.86) | 0.09 (0.01 to 0.16) | 3.4 (0.3 to 6.6) | 0.03 | 0.003 |
| Phone | 2.52 (2.31 to 2.74) | 2.71 (2.50 to 2.93) | 0.19 (0.09 to 0.29) | 7.5 (3.2 to 11.9) | <0.001 |  |
| Chat | 2.70 (2.46 to 2.94) | 2.65 (2.41 to 2.90) | −0.05 (−0.17 to 0.07) | −1.7 (−6.1 to 2.9) | 0.45 |  |
| **Estimated working-day length (h)** |  |  |  |  |  |  |
| Overall | 7.14 (6.74 to 7.54) | 7.21 (6.80 to 7.61) | 0.07 (−0.18 to 0.31) | 0.9 (−2.6 to 4.5) | 0.59 | 0.29 |
| Phone | 7.48 (7.04 to 7.93) | 7.65 (7.20 to 8.10) | 0.17 (−0.16 to 0.49) | 2.2 (−2.2 to 6.8) | 0.31 |  |
| Chat | 6.66 (6.14 to 7.18) | 6.56 (6.03 to 7.08) | −0.10 (−0.49 to 0.28) | −1.6 (−7.3 to 4.5) | 0.59 |  |
| **Contact duration (min)** |  |  |  |  |  |  |
| Overall | 20.23 (19.96 to 20.50) | 20.14 (19.87 to 20.41) | −0.09 (−0.40 to 0.22) | −0.5 (−2.0 to 1.1) | 0.56 | 0.09 |
| Phone | 20.18 (19.84 to 20.53) | 20.31 (19.97 to 20.66) | 0.13 (−0.28 to 0.54) | 0.7 (−1.4 to 2.7) | 0.53 |  |
| Chat | 20.29 (19.86 to 20.72) | 19.87 (19.44 to 20.31) | −0.42 (−0.91 to 0.07) | −2.1 (−4.5 to 0.4) | 0.09 |  |

In telephone consultations, AI intervention periods were associated with shorter inter-contact intervals, with an adjusted mean reduction in time of 1.69 minutes per interval (95% CI, −2.58 to −0.81; P<0.001), whereas inter-contact intervals did not differ significantly overall or in chat consultations. Within-nurse changes in daily contact volume varied substantially (Figure 3).

**Figure 3.**
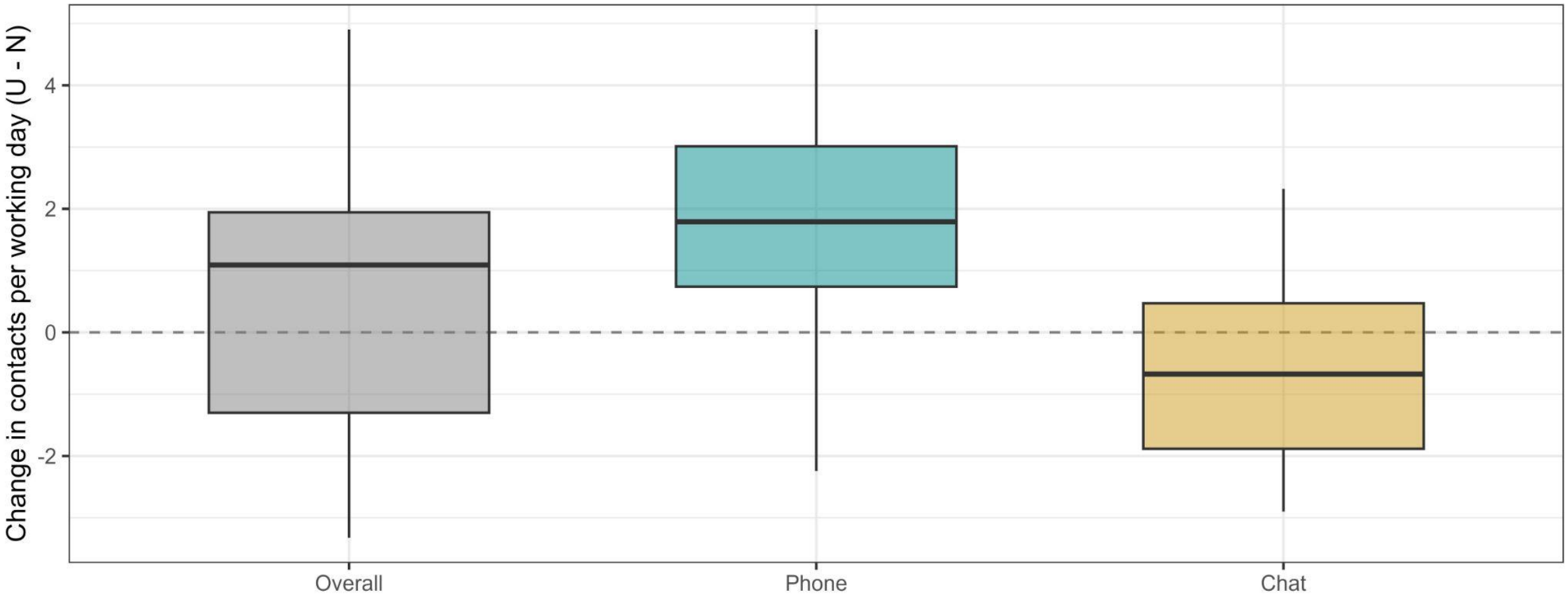
Distribution of change in contacts per working day for overall population as well as phone and chat separately. (U - N) = AI tool in use - AI tool not in use.

Daily contact volume was higher during AI periods in 18 of 29 nurses (62.1%) overall; in 14 of 17 (82.4%) in telephone consultations (median within-nurse difference, 1.79 contacts per working day; interquartile range [IQR], 0.74 to 3.01); and in 5 of 13 (38.5%) in chat consultations (median, −0.67; IQR, −1.88 to 0.47). The random-slope standard deviation of the intervention effect was 1.38 contacts per working day, indicating substantial between-nurse heterogeneity. Repeated contacts within seven days, analyzed as an exploratory safety end point, did not differ significantly between AI and non-AI periods (20.3% vs 21.9%, p = 0.26).

Five telephone and three chat nurses had no logged AI use. The median proportion of contacts with logged AI use was 87.2% overall, 94.9% in telephone and 77.5% in chat consultations. In per-protocol analyses, the effect increased to 1.18 contacts per working day (95% CI, 0.25 to 2.11) overall and 2.39 (95% CI, 1.17 to 3.62) in telephone consultations, with no effect in chat (Table 2). In the questionnaire, 14 of 15 nurses reported that the AI scribe had decreased documentation time and improved documentation quality; two thirds reported improved patient safety and one third no effect. The net promoter score (NPS) was 93.

## Discussion

In this randomized crossover trial, access to an AI scribe was associated with an overall increase in the number of patient contacts nurses handled per working day, driven entirely by telephone consultations. In telephone consultations, nurses handled 1.60 more contacts per working day with the scribe than without it, an increase of 8.7%, and the effect was larger in per-protocol analysis. In chat consultations, the scribe had no effect. The gain did not come from longer working days or shorter patient contacts, both of which were unchanged, but from a 1.69-minute mean reduction in the interval between contacts.

Our findings suggest that the productivity gains expected of AI scribes are achievable in settings that allow them to be realized. Studies in physicians have consistently shown modest time savings with little or no gain in capacity,^6,8,10^ leading to the conclusion that AI scribes are not yet productivity tools.^3^ These studies were done in appointment-based ambulatory practice, where visit volume is set by scheduling templates.^11^ In such settings, time saved has little opportunity to become additional care. In our study, the contacts are handled from a shared queue, and time saving can directly translate to increased throughput. Similarly, in queue-based emergency departments, human scribes increased physicians’ productivity by 15.9%, in line with our results.^17^

A chat consultation already produces a written record, and in our setting, it was preceded by an automated symptom assessment that generated a structured summary of the patient’s symptoms, leaving little documentation for the scribe to take over, while copying text into the scribe added a step to each contact. Nurses could also hold several chat conversations at once, documenting one while waiting for replies in others. Similarly, in patient-portal messaging, AI-drafted replies did not reduce physicians’ reply time.^18^ Benefit also depended on the user. Even in telephone consultations, where the overall effect was clear, three of 17 nurses handled fewer contacts with the scribe than without it, and in chat consultations the direction of change varied between nurses. Part of this variation reflected non-use: eight nurses had no logged use, and excluding low users amplified the telephone effect. Average effects can therefore conceal substantial differences between individuals, as documented in other settings.^10,13,19^ Nurses’ perceptions were almost uniformly positive (NPS 93; 14 of 15 respondents reported time savings), whereas measured gains were confined to telephone consultations, consistent with evidence that perceived and measured benefits of AI scribes diverge.^13^

For health systems, these findings have two practical implications. First, the capacity gain is of a size that matters for service planning. As an illustration, an 8.7% increase in a 17-nurse telephone service is equivalent to about 1.5 additional full-time nurses, and in a queue-based service such gains translate directly into better access. If reproduced, such gains could support task-sharing towards nurse-led first-contact services amid workforce shortages. Second, AI scribes may need to be evaluated and procured workflow by workflow rather than product by product. The same tool, in the same organization and period, increased throughput where it removed steps and not where it added them, so procurement may need to require integration with the systems in which documentation actually takes place.

This study has several strengths. Allocation was randomized and all nurses in the service participated, avoiding the self-selection of enthusiastic adopters that affects most observational studies.^8^ The primary outcome was an objective measure of throughput from routine records, independent of self-report and billing, and vendor usage data allowed us to distinguish the effect of access to the scribe from the effect of its use. The trial was preregistered and done under routine operating conditions. Embedding the trial in a region-wide service where the scribe was already in routine use supports generalizability to other first-contact telehealth services.

The study also has limitations. The number of nurses was small and the intervention periods were short. Nurses were experienced users, so the effect reflects withdrawal and reintroduction of an established tool rather than early adoption. Use of the scribe was recommended but not mandatory; the primary analysis therefore estimated the effect of access. Because nurses worked almost exclusively in one modality, the comparison between telephone and chat consultations was not randomized and may partly reflect differences between nurses. It also combines differences in the nature of the work with differences in integration, which our design cannot separate. Throughput can increase only when demand exceeds capacity; calendar-date fixed effects mitigate this but cannot fully account for it. Only half of the nurses answered the questionnaire, and responses may reflect expectation effects. Finally, the study was done in a single Finnish wellbeing services county with a single scribe product, and the findings require confirmation in other settings, products and professional groups.

In conclusion, the productivity gains expected of AI scribes were observed in nurse-led telephone consultations, where time saved could become additional care, throughput could be measured directly, and the scribe captured the conversation without additional steps. These gains were achieved by introducing the tool alone, without changes to service targets or ways of working, and may be larger when AI scribe is combined with active change management.

No such gain was seen in chat consultations, where the tool added a step to each contact and nurses could handle several conversations at once, and benefits varied between nurses. Because we did not objectively measure documentation quality or patient safety, these gains should not be assumed to come without cost. Future evaluations of AI scribes may extend beyond physicians, measure throughput directly in settings where gains can be realized, compare integrated and stand-alone deployments, combine the scribe with changes in how work is organized, follow effects over longer periods, and assess documentation quality, patient safety and clinicians’ experience alongside productivity.

## Data Availability

Due to sensitive nature of the data, the research permit prevents public sharing of the data.

## Author contributions

VV conceptualized and designed the study with ES and was responsible for the data analysis. SH contributed to the implementation and design of the study in the clinical organization. JH contributed to the description of the intervention and the usage data, and to writing the manuscript. Responsibility for the study design

## References

1. Poon, E. G., Lemak, C. H., Rojas, J. C., Guptill, J. & Classen, D. Adoption of artificial intelligence in healthcare: survey of health system priorities, successes, and challenges. J. Am. Med. Inform. Assoc. 32, 1093–1100 (2025).

2. NHS England » Guidance on the use of AI-enabled ambient scribing products in health and care settings. https://www.england.nhs.uk/long-read/guidance-on-the-use-of-ai-enabled-ambient-scribing-products-in-health-and-care-settings/.

3. Kim, E., Liu, V. X. & Singh, K. AI Scribes Are Not Productivity Tools (Yet). NEJM AI 2, (2025).

4. Chowdhury, A. et al. Comparing ambient scribes: a randomized crossover clinical trial addressing ambient scribe technologies’ impact on physician burnout. J. Am. Med. Inform. Assoc. 33, 990–999 (2026).

5. Afshar, M. et al. A Pragmatic Randomized Controlled Trial of Ambient Artificial Intelligence to Improve Health Practitioner Well-Being. NEJM AI 2, (2025).

6. Lukac, P. J. et al. Ambient AI Scribes in Clinical Practice: A Randomized Trial. NEJM AI 2, (2025).

7. Liu, T.-L. et al. Does AI-Powered Clinical Documentation Enhance Clinician Efficiency? A Longitudinal Study. NEJM AI 1, (2024).

8. Pearlman, K., Wan, W., Shah, S. & Laiteerapong, N. Use of an AI Scribe and Electronic Health Record Efficiency. JAMA Netw. Open 8, e2537000–e2537000 (2025).

9. Booth, S. E. et al. Impact of Unrestricted Artificial Intelligence Scribe Deployment in a Single Health System on Clinician Workload and Productivity : A Quality Improvement Study. Ann. Intern. Med. 179, 1545–1555 (2026).

10. Rotenstein, L. S. et al. Changes in Clinician Time Expenditure and Visit Quantity With Adoption of Artificial Intelligence–Powered Scribes: A Multisite Study. JAMA 335, 1408–1417 (2026).

11. Holmgren, A. J. et al. Ambient Artificial Intelligence Scribes and Physician Financial Productivity. JAMA Netw. Open 9, e2553233–e2553233 (2026).

12. Arndt, B. G. et al. Tethered to the EHR: Primary Care Physician Workload Assessment Using EHR Event Log Data and Time-Motion Observations. Ann. Fam. Med. 15, 419–426 (2017).

13. Adler-Milstein, J. et al. Subjective and objective impacts of ambulatory AI scribes. Am. J. Manag. Care 32, 34–40 (2026).

14. World Health Organization. State of the World’s Nursing 2025: Investing in education, jobs, leadership and service delivery. articulo 103–106 (2025).

15. Garcia Sanchez, C. et al. Use of ambient AI scribe in physicians’ clinical documentation: a protocol for a systematic review on effectiveness, efficiency, and satisfaction. BMJ Open 16, 115562 (2026).

16. Schwabe, K., Ferizaj, D., Neumann, S., Strube-Lahmann, S. & Lahmann, N. Time Savings Through an AI Speech Assistant for Nursing Documentation: Pre-Post Time-Motion Study in German Long-Term Care. J. Med. Internet Res. 28, e86078 (2026).

17. Walker, K. et al. Impact of scribes on emergency medicine doctors’ productivity and patient throughput: multicentre randomised trial. BMJ 364, (2019).

18. Tai-Seale, M. et al. AI-Generated Draft Replies Integrated Into Health Records and Physicians’ Electronic Communication. JAMA Netw. Open 7, e246565–e246565 (2024).

19. Yu, F. et al. Heterogeneity and predictors of the effects of AI assistance on radiologists. Nature Medicine 2024 30:3 30, 837–849 (2024).

